# Promoting Cardiometabolic Health in Psychiatric Settings: A Provider-Facing Educational Intervention for Bipolar Disorder

**DOI:** 10.64898/2026.12.20.26371058

**Authors:** Alexandra H. Vinson, Maria Stevens, Nikira Rajah, Angie Curti, Mark Frye, Jennifer L. Kruse, David J. Bond, David J. Miklowitz, Fernando Goes, Samuel T. Savitz

## Abstract

**Background and objective:** Individuals with bipolar disorder (BD) have roughly double the prevalence of cardiometabolic conditions compared to the general population. Cardiometabolic risk can be elevated by lifestyle factors and by medications used to treat BD. The objective of this study was to deliver a brief intervention to enhance clinicians’ ability to promote cardiometabolic health by teaching updated prescribing practices and motivational interviewing (MI) techniques.

**Methods:** The intervention was delivered as a Grand Rounds presentation at 11 sites participating in the Breakthrough Discoveries for thriving with Bipolar Disorder (BD^2^) initiative. The curriculum was developed by a multi-disciplinary team. Surveys measured participant learning and attitudes, and implementation outcomes were used to evaluate intervention delivery.

**Results:** 395 participants responded to pre/post session surveys, including 176 participants who completed both surveys. In 67 licensed prescribers who completed both surveys, there were statistically significant (p<0.001) increases in confidence with prescribing metformin, atypical antipsychotics with lower weight liability, weight-management combination medications, and GLP-1 receptor agonists following the education provided in the intervention. Participants demonstrated correct knowledge of MI, in contrast to their less frequent use and low-to-moderate comfort employing these techniques. Implementation outcomes demonstrated high acceptability, adoption, appropriateness and fidelity of the intervention.

**Conclusion:** An educational intervention to promote cardiometabolic health delivered as a Grand Rounds presentation at 11 BD^2^ sites significantly improved provider confidence to revise prescribing practices and provided education on evidence-based strategies to support patient behavior change. Future studies will investigate whether brief education on cardiometabolic health translates into different prescribing patterns.

## INTRODUCTION

The prevalence of cardiometabolic conditions among individuals with bipolar disorder (BD) is roughly double the prevalence of the general population (Vancampfort et al., 2013). Lifestyle factors and health behaviors, such as disrupted sleep, smoking, elevated stress levels, or insufficient exercise, contribute to this risk (Scott & Happell, 2011). Medications commonly used to treat BD, such as second-generation antipsychotics, are also a risk factor for weight gain and cardiometabolic disease (Ferns, 2018; Martin et al., 2016). Given the increased prevalence of cardiometabolic conditions and risk factors, evidence-based treatment of cardiometabolic disease and cardiometabolic health promotion is critical to improving physical wellness and preventing morbidity and mortality in patients with BD.

Early screening and proactive medical management are especially important in this population since patients who are diagnosed with BD face greater barriers in accessing care (Murphy & Daumit, 2023). After diagnosis of cardiometabolic conditions, coordinated clinical management is necessary for maintaining and improving health (Correia et al., 2026). Research has shown that therapeutic approaches using GLP-1 receptor agonists, metformin, and topiramate can be effective in mitigating cardiometabolic risk and improving outcomes among patients with severe mental illness (Carolan et al., 2025; Correia et al., 2026). Patient education and lifestyle interventions within an integrated care setting are associated with improvements body mass index (BMI), waist circumference, hemoglobin A1c, and blood pressure among adults with serious mental illness (Fenton et al., 2021). Motivational interviewing is an important therapeutic strategy to support behavior change (Murphy & Daumit, 2023). These findings support a comprehensive management approach in which clinicians encourage patient lifestyle changes (Fenton et al., 2021).

This body of work demonstrates the value in better management of metabolic health in psychiatric settings. Given individuals with BD face barriers to accessing care, those already followed in mental health settings would benefit from metabolic health management delivered in the same setting. However, psychiatric clinicians who provide regular care for individuals with BD may feel under-prepared to monitor and manage metabolic health or may view such management as outside their scope of practice (Reiter-Brennan et al., 2021). Together, these factors contribute to the underutilization of pharmacologic interventions for weight management among individuals with BD (Achour et al., 2026). Addressing this gap by enabling psychiatrists to recognize and initiate treatments for metabolic health, and/or to collaborate closely on its management, is therefore critical to improving patient outcomes (Shin et al., 2024).

While existing literature has established the importance of clinician education to improve the rates of cardiometabolic monitoring, there are fewer reports of clinician-facing educational interventions to improve prevention and treatment of cardiometabolic disease among individuals with BD. Educational interventions are one strategy to improve clinicians’ familiarity and confidence when addressing metabolic health in individuals with BD or other serious mental illness. Continuing medical education, educational workshops, and targeted trainings improve rates of metabolic monitoring (Antony et al., 2024; Binford et al., 2012; Lilley, 2026; Michael & MacDonald, 2020; Viglione & Short, 2021). Educational interventions also increase clinician knowledge and confidence in monitoring and interpreting metabolic results while reducing provider-perceived barriers to routine implementation (Lilley, 2026). Despite these findings, there are few reports of clinician-facing educational interventions to improve prevention and treatment of cardiometabolic disease among individuals with BD.

To address this need, the Breakthrough Discoveries for thriving with Bipolar Disorder (BD^2^) Learning Health Network (LHN) developed an educational intervention to increase healthcare providers’ knowledge, skills and attitudes for managing metabolic health among individuals with BD. This report describes the intervention and evaluates its impact on provider confidence and intent to practice.

## METHODS

### Study Design

The educational intervention, “Collaborative Conversations for Heart and Brain Health,” was delivered as a Grand Rounds presentation with an educational pre/post-test at BD^2^ participating sites. The analysis was deemed exempt from review by the BRANY (Biomedical Research Alliance of New York) Internal Review Board under exemption category 1 for educational research. The study is presented in accordance with recommended practices for reporting educational interventions (Olson & Bakken, 2017; **Appendix A**).

### Setting

BD^2^ is a collaborative research initiative with the vision that all individuals with bipolar disorder thrive. BD^2^ aims to support thriving by pairing a Learning Health Network (LHN) with a longitudinal cohort study to form an Integrated Network that includes 11 sites (Savitz et al. 2025). The educational intervention was delivered at each BD^2^ site between June 2025 and August 2026: Johns Hopkins University, Mass General Brigham-Mclean, Mayo Clinic, The Feinstein Institutes for Medical Research, Ottawa Hospital Research Institute, The University of Texas Health Science Center at Houston, University of California Los Angeles, University of California San Diego, University of Cincinnati/Lindner Center of HOPE, University of Michigan, Heinz C. Prechter Bipolar Research Program; and University of Texas at Austin.

### Intervention Development

We assembled a multi-disciplinary curriculum team of experts in medical management of bipolar disorder and obesity, motivational interviewing/motivational enhancement (MI/ME), learning health systems, and educational research to develop and refine the content for the educational intervention. Through an iterative, collaborative process, the curriculum team developed a slide deck and pre/post questionnaire, and provided support to each site team as they delivered the intervention.

The program theory that underpins the development of our intervention is the Learning Health System (LHS) model (Olson, Aisner & McGinnis, 2007; Foley & Horwitz, 2025). As the BD^2^ Integrated Network matures, all sites will engage in developing and testing data-driven interventions to kick off iterative “learning cycles.” The LHS learning cycle maps the relationship between data, knowledge, and performance and organizes iterative cycles of improvement (**Figure 1**). Each intervention has an initial learning cycle that sets the stage for additional iterative work; in this report, we describe the foundational intervention we used to initiate learning cycles focused on improving thriving for patients living with BD by emphasizing physical health.

**Figure 1:**
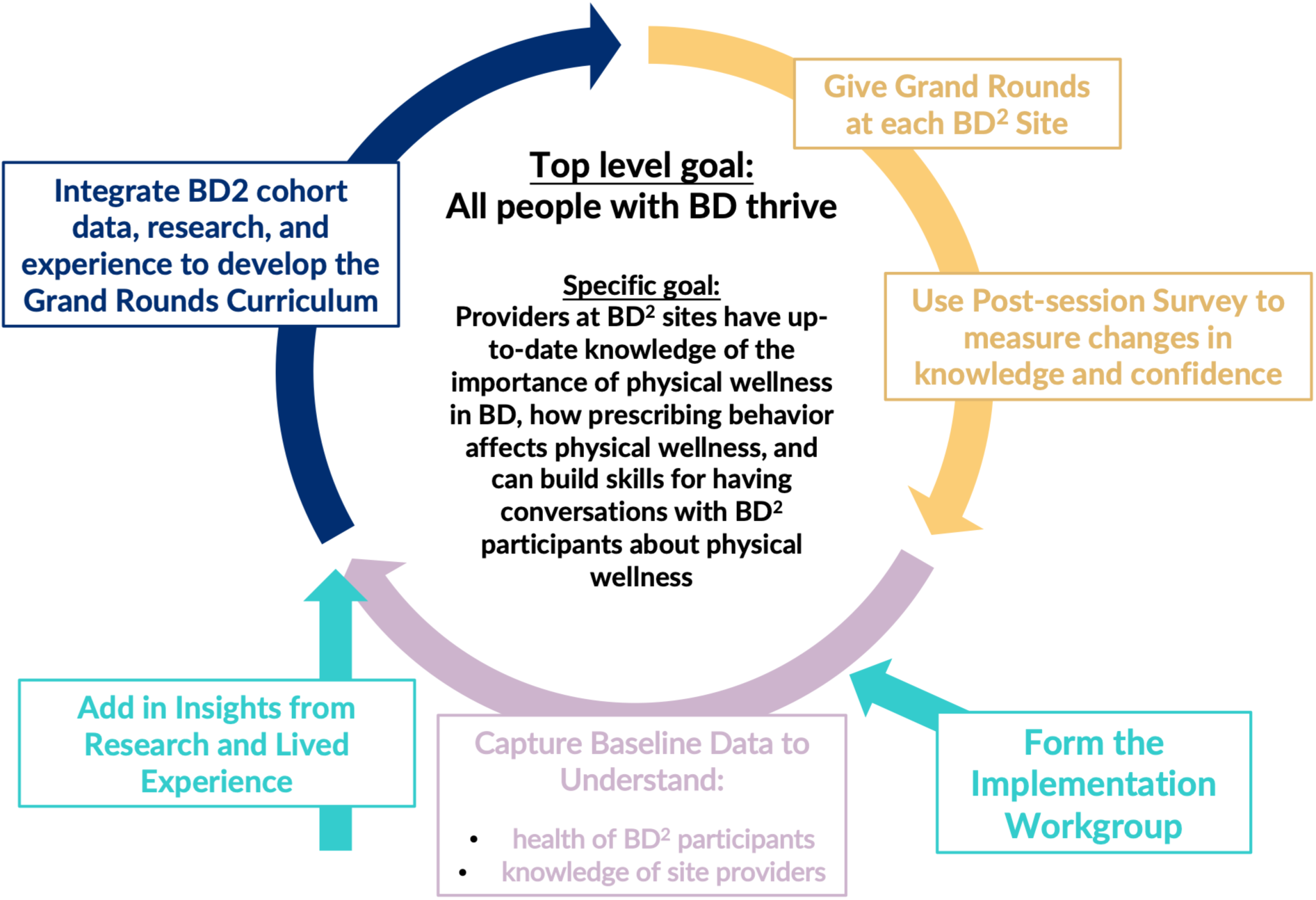
Learning Health System Learning Loop for Grand Rounds Intervention

We developed the intervention using the six-step curriculum development approach, a gold-standard approach to educational curriculum design, that includes: 1) a general needs assessment, 2) targeted needs assessment, 3) goals and objectives, 4) educational strategies, 5) assessment, and 6) program evaluation (Thomas et al. 2022). To evaluate the impact of the intervention across levels of individual and organizational learning, we used Kirkpatrick’s model (Kirkpatrick & Kirkpatrick, 2006) for evaluating the outcomes of educational interventions and Proctor et al.’s (2011) implementation outcomes of acceptability, adoption, appropriateness, and fidelity for evaluating the success of the implementation process. Additional details are included in **Appendix A**.

The intervention was delivered as a 60-90 minute in-person, hybrid, or virtual lecture depending on the institution’s Grand Rounds format. Pre- and post-assessments were used to measure changes in participants’ knowledge, skills and attitudes. Pre- and post-test responses were linked with the use of a participant-created nonsense identifier, which they were asked to create during the pre-test and re-enter when beginning the post-test. The pre-test asked participants who were licensed prescribers to share their current practice regarding prescribing medications that support cardiometabolic health. On both the pre- and post-test, prescribers were also asked to report their confidence (Likert scale: 1=Not at all confident to 5=Extremely confident) in prescribing GLP-1 receptor agonists, metformin, antipsychotic treatment options with lower risk of metabolic side effects, and combination treatments (Naltrexone-bupropion or phentermine-topiramate) for weight loss. Prescribing clinicians, non-prescribing clinicians, and trainees were also asked to respond to questions about their familiarity, confidence, likelihood of using, and knowledge about motivational interviewing/motivational enhancement (MI/ME) techniques.

Implementation outcomes (Proctor et al. 2011) were continuously monitored through audits of the pre/post-survey data and through ongoing implementation support to site teams. We selected four implementation outcomes for monitoring and evaluation:

#### Acceptability

The perceived relevance of Grand Rounds content to respondents’ clinical practice, as measured on the post-session survey.

#### Adoption

The number of site teams agreeing to deliver the Grand Rounds intervention at their site.

Appropriateness: The number of institutions agreeing to accept our Grand Rounds proposal onto their annual presentation schedule.

#### Fidelity

The number of sites making only allowable adaptations to intervention content and delivery, as assessed on a review of each site’s final slide deck and pre/post-session survey data.

All of these constructs are appropriate to be measured prior to or at implementation (Proctor et al. 2011).

### Participants

The study participants included individuals attending a Grand Rounds session who responded to either the pre- or post-survey. While all 11 sites delivered the intervention, one site was excluded from analysis due to intervention adaptations that included not collecting the pre- and post-survey data. Additionally, one individual was excluded from the linked prescriber analysis of prescribing confidence due to site-level modifications to the curriculum.

### Statistical Analysis

Cohort characteristics were summarized descriptively using frequencies and percentages.

Survey questions were also descriptively analyzed (**Appendix A**). Because some survey questions changed during the curriculum revision, we separated the corresponding outcomes into pre- and post-revision cohorts. To evaluate changes in prescriber confidence across four distinct medication scenarios, we analyzed individual within-subject change scores, calculated as the post-intervention score minus the baseline pre-intervention score. Statistical analyses were restricted to prescribers who fully completed both the pre- and post-intervention assessments.

We applied a linear regression framework using the Wild Cluster Bootstrap (WCB) to test whether prescribers’ overall mean confidence change differed significantly from zero while accounting for site-level clustering (Cameron, Gelbach & Miller, 2008). We implemented Webb’s six-point weights over 9,999 bootstrap replications (Webb, 2023). All analyses were conducted in R.

## RESULTS

### Participants

The pre/post survey received 395 unique responses (**Table 1**), which included 176 participants who completed both the pre and post questionnaire, and whose responses could be linked via the participant-generated nonsense identifier. Of the 176 participants with linked pre and post questionnaires, 67 were prescribers.

**Table 1:** Participant Characteristics.

| **Characteristic** | **All Respondents<br>N=395** | **Linked Respondents<br>N=176** | **Linked Prescriber Respondents<br>N=68** |
|  | Frequency (%) | Frequency (%) | Frequency (%) |
|---|---|---|---|
| **Role** |  |  |  |
| Licensed Prescriber | 175 (46.5%) | 72 (40.9%) | 68 (100%) |
| Non-prescribing Clinician | 75 (19.9%) | 32 (18.2%) | NA |
| Trainee | 34 (9%) | 12 (6.8%) | NA |
| Non-Clinician | 80 (21.3%) | 53 (30.1%) | NA |
| No longer Practice | 12 (3.2%) | 7 (4.0%) | NA |
| Missing | 19 | 0 | 0 |
| **Part of BD<sup>2</sup> Site** |  |  |  |
| Yes | 56 (16%) | 31 (17.6%) | 56 (16.0%) |
| No, but familiar | 98 (28.1%) | 49 (27.8%) | 98 (28.1%) |
| No, but unfamiliar | 195 (55.9%) | 96 (54.5%) | 195 (55.9%) |
| Missing | 46 | 0 | 0 |
| **Revision Status** |  |  |  |
| Pre Revision | 174 (44.1%) | 65 (36.9%) | 174 (44.1%) |
| Post Revision | 221 (55.9%) | 111 (63.1%) | 221 (55.9%) |

*Note:* Percentages do not include missing values.

### Implementation Outcomes

Acceptability, adoption, appropriateness, and fidelity were all high. Acceptability: of 159 prescribing clinicians, non-prescribing clinicians, and trainees who completed the post-test, 82 (51%) strongly agreed and 57 (35%) agreed that the content presented in the Grand Rounds was applicable to their clinical practice (**Supplement**). Adoption: all 11 site teams agreed to deliver the Grand Rounds intervention at their site. Appropriateness: all 11 institutions agreed to accept our proposal for the Grand Rounds presentation onto their Grand Rounds schedule. Fidelity: 9/11 sites made only allowable adaptations to the intervention content and 10/11 delivered the pre/post-session survey.

### Medication Prescribing

Prescribers reported being unlikely to initiate treatment with GLP-1 receptor agonists. Of the 122 prescribers who completed the pre-test, 77 (63%) reported that they do not initiate GLP-1 receptor agonists for their patients (**Table 2**). A further 27 (22%) prescribers manage these medications if initiated by primary care or other specialty care, but do not initiate those medications themselves. Only 11 (9%) prescribers occasionally and 3 (2%) regularly initiate GLP-1 receptor agonists.

**Table 2:** Pre-Questionnaire Prescribing Practices.

| **Responses** | **Frequency (%)** |
|---|---|
| **Which of these statements best describes your current practice?** |  |
| I do not initiate GLP-1 agonists for my patients | 77 (63.1%) |
| I occasionally initiate GLP-1 agonists for my patients with overweight/obesity | 11 (9.0%) |
| I regularly initiate GLP-1 agonists for my patients with overweight/obesity | 3 (2.5%) |
| I will manage these if initiated by primary care/other specialty care, but I do not initiate these medications | 27 (22.1%) |
| Other (write in) | 4 (3.3%) |
| Missing | 5 |
| **Which of these statements best describes your current practice?** |  |
| I have never prescribed Metformin for my patients | 10 (8.2%) |
| I am not comfortable prescribing Metformin for my patients | 6 (4.9%) |
| I am comfortable prescribing Metformin for my patients | 99 (81.2%) |
| I will manage Metformin if initiated by primary care/other specialty care, but I do not initiate Metformin | 5 (4.1%) |
| Other (write in) | 2 (1.6%) |
| Missing | 5 |
| **When initiating an antipsychotic medication known to have moderate to severe adverse metabolic side effects, how often do you concurrently initiate metformin (e.g. to mitigate/prevent antipsychotic-associated weight gain)?** |  |
| Never | 17 (13.9%) |
| Rarely, less than 10% of the time | 31 (25.4%) |
| Occasionally, about 30% of the time | 28 (23%) |
| Sometimes, about 50% of the time | 28 (23%) |
| Frequently, about 70% of the time | 9 (7.4%) |
| Usually, about 90% of the time | 5 (4.1%) |
| Every time I initiate a weight-liable medication | 4 (3.3%) |
| Missing | 5 |

*Note:* Percentages do not include missing values.

**Table 3:**
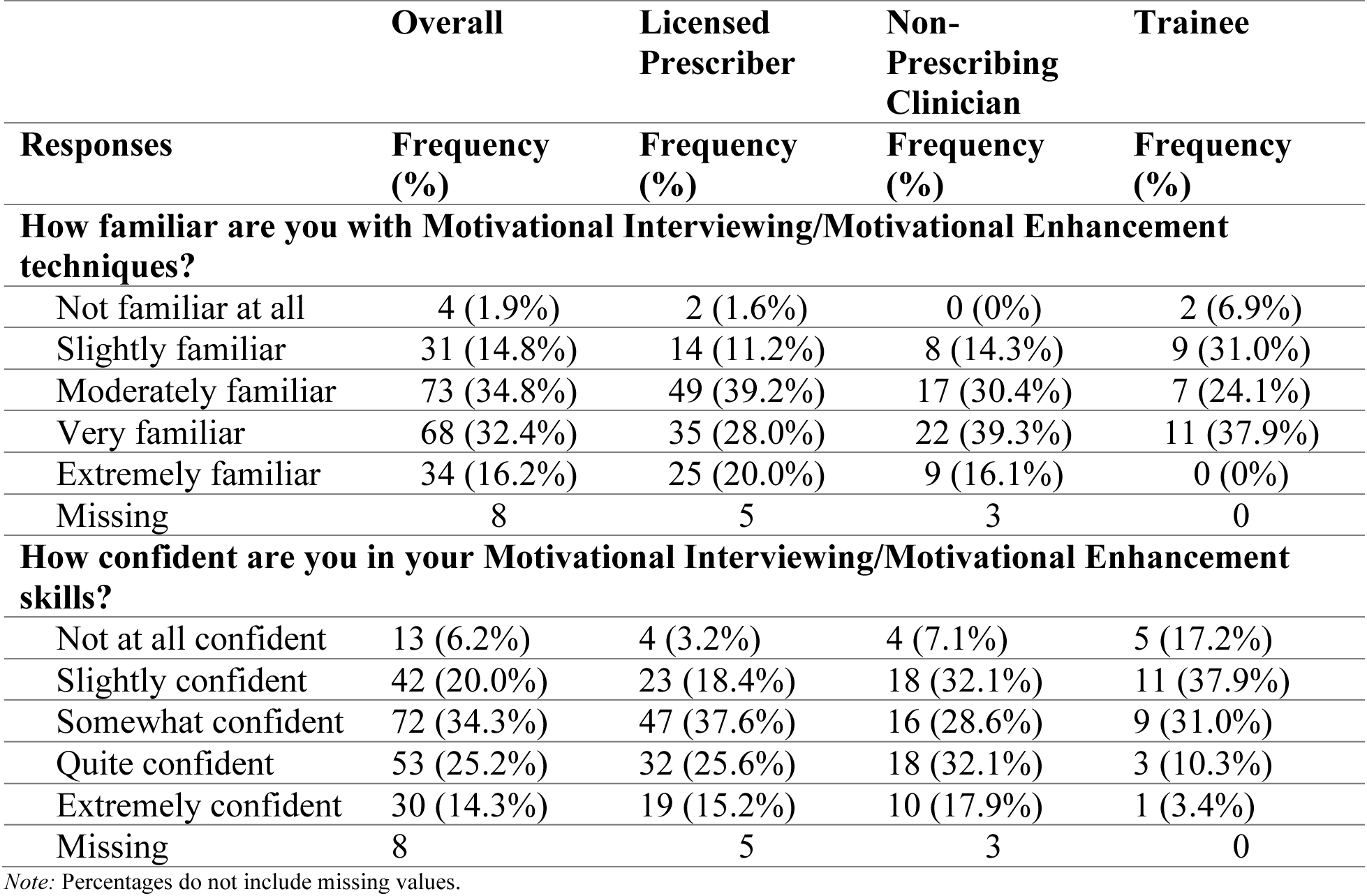
Pre-Questionnaire Motivational Interviewing/Motivational Enhancement by Provider Type.

Prescriber respondents were more likely to initiate metformin for weight management in psychiatric settings than GLP-1 receptor agonists, despite GLP-1 agonists demonstrating markedly greater evidence of efficacy. Most prescribers (81%) reported that they were comfortable prescribing metformin, with only 8% reporting that they have never prescribed metformin for their patients. However, when asked if they ever initiated metformin to mitigate weight gain when prescribing atypical antipsychotics with known adverse weight-gain consequences, 39% never or rarely and 45% occasionally or sometimes co-initiated metformin. Only 18 (14%) of prescribers co-initiated metformin frequently, usually, or every time they prescribed a weight-liable atypical antipsychotic.

The linked pre/post-test responses showed increased confidence in prescribing after the educational intervention. For all four medication categories (metformin, atypical antipsychotics with lower weight liability, weight-management combination medications, and GLP-1 receptor agonists), providers reported statistically significant (*p*<0.001) increases in confidence following the intervention (**Supplement**). The mean change scores increased by at least a half of a Likert scale point for each medication category and the distribution of the Likert ratings shows a rightward shift in prescribing confidence across all medication categories (**Figure 2**). The pre-intervention and post-intervention means across the medication categories were higher with the older, lower-efficacy agents (e.g., metformin) than the highly effective but more recently FDA-approved agents (e.g., GLP-1 receptor agonists).

**Figure 2A-D:**
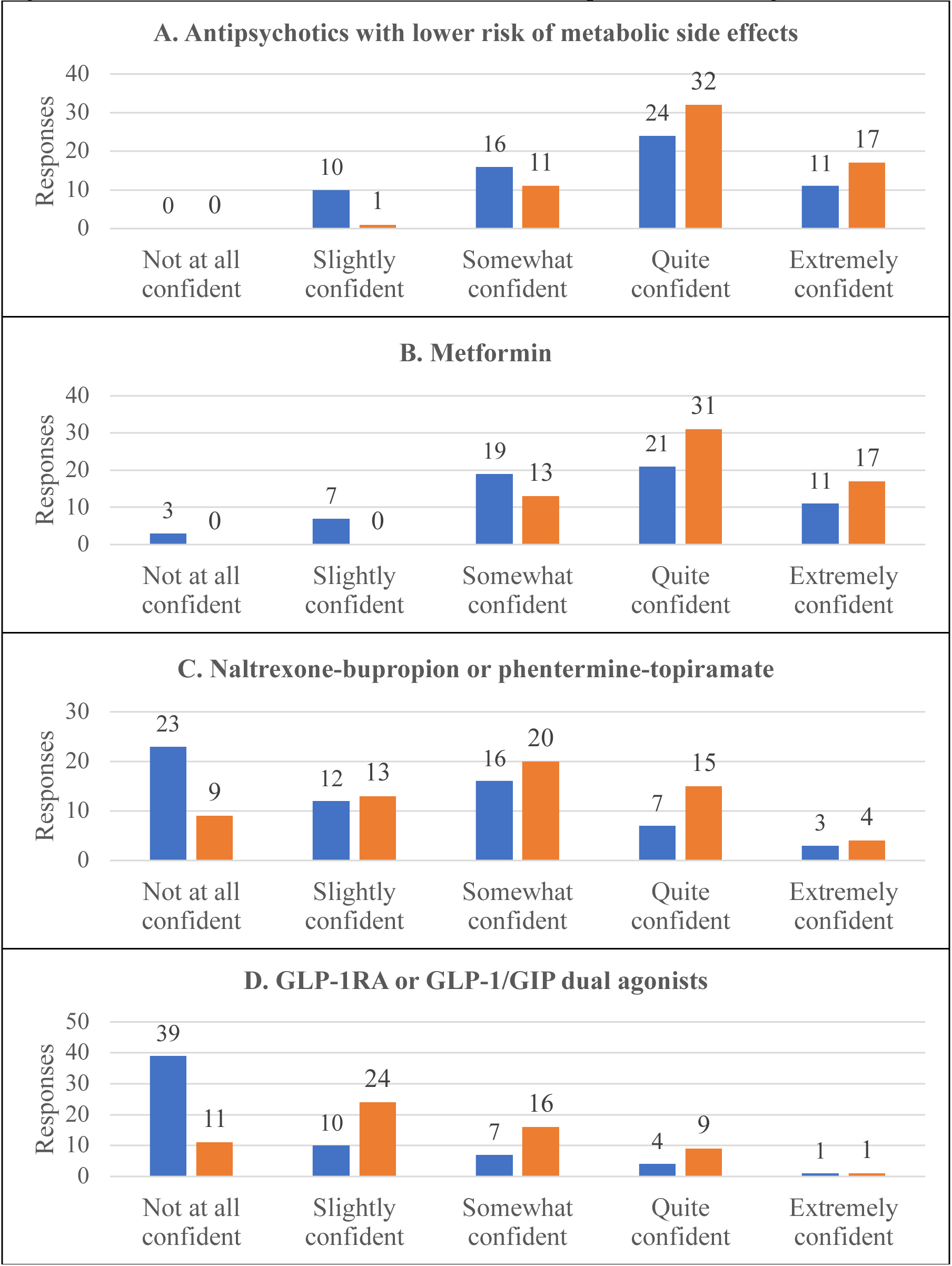
Pre-to-Post Intervention Shifts in Self-Reported Prescribing Confidence *Note:* All outcomes measured on a 5-point Likert scale ranging from not at all confident (1) to extremely confident (5). The total number of responses (61) for each question includes all respondents who answered both the pre and post questions.

### Motivational Interviewing/Motivational Enhancement

Of 210 participants who responded to MI/ME questions, 34 (16%) rated themselves as extremely familiar and 68 (32%) as very familiar with MI/ME. A further 73 (35%) were moderately familiar, 31 (15%) were slightly familiar and only 4 (2%) were not familiar at all with MI/ME techniques. These same participants were also asked to rate their confidence in their own MI/ME skills. While 30 (14%) were extremely confident and 53 (25%) quite confident, the majority of participants described themselves as only somewhat (72; 34%), slightly (42; 20%), or not at all confident (13; 6%) (**Table 4**). Clinicians also varied in how likely they were to use MI/ME techniques in conversations about physical wellness, with half of respondents reporting that they used MI/ME frequently (63; 40%) or almost every time (16; 10%).

**Table 4:** Post-Questionnaire Motivational Interviewing/Motivational Enhancement by Before and After Curriculum Revision.

|  | **Overall** | **Before Revision** | **After Revision** |
| **Responses** | **Frequency (%)** | **Frequency (%)** | **Frequency (%)** |
|---|---|---|---|
| **How frequently do you employ Motivational Interviewing/Motivational Enhancement techniques when talking with patients/clients about physical wellness?** |  |  |  |
| Never | 6 (3.8%) | 5 (8.6%) | 1 (1%) |
| Almost never | 12 (7.6%) | 4 (6.9%) | 8 (8.1%) |
| Occasionally/Sometimes | 60 (38.2%) | 24 (41.4%) | 36 (36.4%) |
| Frequently use | 63 (40.1%) | 21 (36.2%) | 42 (42.4%) |
| Almost every time | 16 (10.2%) | 4 (6.9%) | 12 (12.1%) |
| Missing | 2 | 1 | 1 |
| **Based on what you learned in this presentation, how likely are you to try a motivation enhancement technique when talking with patients/clients about their physical wellness? (Pre-Revision, Among those who responded ‘Never’ or ‘Almost Never’ to prior question)** |  |  |  |
| Somewhat unlikely |  | 1 (11.1%) |  |
| Neither likely nor unlikely |  | 3 (33.3%) |  |
| Somewhat likely |  | 4 (44.4%) |  |
| Extremely likely |  | 1 (11.1%) |  |
| **Based on what you learned in this presentation, how likely are you to increase your use of Motivational Enhancement technique when talking with patients/clients about their physical wellness? (Pre-Revision)** |  |  |  |
| Somewhat unlikely |  | 0 (0%) |  |
| Neither likely nor unlikely |  | 5 (11.9%) |  |
| Somewhat likely |  | 28 (66.7%) |  |
| Extremely likely |  | 9 (21.4%) |  |
| Missing |  | 3 |  |
| **After hearing this Grand Rounds presentation, how do you feel about using motivational interviewing techniques in your practice? (Post-Revision)** |  |  |  |
| I would want more training before proceeding with these strategies |  |  | 7 (7.1%) |
| I would be comfortable trying motivational interviewing, but not for conversations about physical wellness |  |  | 1 (1%) |
| I would be comfortable trying motivational interviewing about physical wellness, but only with my current patients/clients |  |  | 36 (36.4%) |
| I already use motivational interviewing regularly, including for conversations about physical wellness |  |  | 55 (55.6%) |
| Missing |  |  | 1 |

*Note:* Percentages do not include missing values.

Participants’ familiarity, confidence, and likelihood of using MI/ME varied greatly; however, nearly all participants were able to correctly answer a knowledge question about the key clinical strategies in MI/ME. Prior to the curriculum revision, correct responses increased from 82.76% (48/58) at Time 1 to 84.48% (49/58) at Time 2, with only 1 participant shifting from incorrect to correct. Following the curriculum revision, correct responses increased from 89.72 (96/107) at Time 1 to 95.33% (102/107) at Time 2, with only 1 participant shifting from incorrect to correct. Of the 99 participants who responded to this question, 55 (56%) were already using MI/ME regularly. Seven (7%) participants reported that they would want more training before proceeding with these strategies, and a further one respondent (1%) reported that they would be comfortable trying MI/ME, but not for conversations about physical wellness. About one third of participants (36; 36%) reported that after the Grand Rounds presentation, they would be comfortable trying MI/ME in conversations about physical wellness, but only with their existing patients.

## DISCUSSION

In this report of an 11-site educational intervention delivered as a Grand Rounds presentation, we described the development and delivery of an intervention to promote cardiometabolic health in psychiatric settings. This Grand Rounds educational intervention was the inaugural change idea for the BD^2^ LHN and represents educational innovation by targeting BD care providers rather than patients/clients with BD.

Individuals with BD and other serious mental illnesses (SMI) experience disproportionately poor metabolic health relative to the general population, in part related to the iatrogenic effects of medications prescribed for their mental health condition. This in turn contributes to a higher prevalence of downstream medical conditions like diabetes and cardiovascular disease, and increased mortality (Liu et al., 2022; Gimenez-Palomo et al., 2022; Biazus et al., 2023; Motta et al., 2026). Although primary care physicians are well positioned to address medical needs, complex and multifactorial barriers often result in people with SMI receiving suboptimal care for their physical health conditions (Malogianni et al., 2025).

Individuals with SMI who are under treatment for their mental health condition typically see their mental health clinician(s) more regularly for ongoing care than any other clinician, providing frequent opportunities for monitoring and intervention in the mental health care setting. These factors highlight the importance of strengthening mental health clinicians’ knowledge and confidence in utilizing appropriate pharmacologic and behavioral interventions to promote metabolic health for their patients.

This intervention was motivated by a desire to equip clinicians to improve their patients’ cardiometabolic health by revising prescribing practices that contribute to cardiometabolic risk (e.g., reduce prescribing of weight-liable medications when feasible), initiating medications that can improve metabolic health when appropriate (e.g. metformin, GLP-1 receptor agonists), and to enhance patients’ motivation and self-efficacy to modify health-related behaviors by integrating motivational interviewing approaches to discussing physical wellness during clinical encounters. Overall, most participants endorsed the Grand Rounds presentation as relevant to their clinical practice, providing evidence that Kirkpatrick’s first level criterion (*reaction*) was met with this intervention. While satisfaction with an educational intervention does not guarantee learning or behavior change, participants’ reactions to an educational intervention are an important component in understanding participants’ perceived relevance of the content. These perceptions of content relevance also contribute to establishing the acceptability of the Grand Rounds intervention format.

Outcomes pertinent to Kirkpatrick’s second level (individual learning) can be demonstrated with our question about knowledge of MI/ME strategies as well as the attitudes we measured in asking about provider confidence to prescribe Metformin, GLP-1 receptor agonists, combination medications to support weight management, and the selection of antipsychotics with lower risk of adverse weight gain. Our findings concur with related literature that finds psychiatric practitioners are unlikely to prescribe weight management medications (Siskind et al., 2018; Lee et al., 2024; Farache Trajano et al., 2025). Following our intervention, however, prescribers reported higher confidence in prescribing across all four weight management or lower weight-liability medication categories. Nevertheless, conversations around weight and weight management are known to be challenging (Kemp et al., 2025; Rodrigues et al., 2025) and may remain a barrier to successful intervention. In our study, almost all participants demonstrated correct knowledge about MI/ME strategies on the pre-test; yet, high knowledge about MI/ME strategies but low confidence about using these skills highlights the disjuncture between knowledge and practice.

The remaining levels in Kirkpatrick’s model measure outcomes related to *behavior change* and *system change* due to an intervention. Our intervention was not designed to directly measure those outcomes, not least because measuring behavior and system change relies on time elapsing after the intervention. However, following the Grand Rounds, one third of participants reported that they would be comfortable trying MI/ME in conversations about physical wellness, but only with their existing patients, suggesting the importance of rapport in mediating providers’ willingness to try recommended practice changes (Kirkpatrick’s level three, *behavior change*).

As the first change idea for the BD^2^ LHN, the Grand Rounds intervention represented educational innovation because it targeted BD care providers rather than directly targeting patients/clients with BD. By designing the intervention for a target population of healthcare providers, we set the stage to drive individual learning and organizational change in line with the LHS model (Olson, Aisner & McGinnis, 2007; Foley & Horwitz, 2025). Specifically, the outcomes of our assessment and evaluation allow us to set a baseline at all BD^2^ sites, so that we can prospectively design additional interventions that will allow us to drive behavior and systems change. Consistent with the LHS model used as our program theory, examining impact on provider behavior and systems change will also help BD^2^ LHN leadership determine what additional interventions are needed to improve BD^2^ participants’ physical health and thriving.

Through this inaugural intervention, we observed the value that a multi-disciplinary curriculum development team can bring to designing an intervention that is pertinent to the care delivered by healthcare providers with different professional backgrounds and roles.

Additionally, the curriculum team gained valuable insight into implementation outcomes and were able to refine processes for providing implementation support and guidelines to site-level teams. Due to the broad acceptability of the intervention content, the success of adoption and appropriateness, as well as its potential for helping to set baseline knowledge, skills, and attitudes at BD^2^ sites, we will reuse this intervention format to design future Grand Rounds interventions to increase provider knowledge and skills for other high-yield focus areas, such as substance use. We will introduce additional implementation support to ensure that the intervention is delivered with high fidelity across all BD^2^ sites.

A fundamental limitation of educational interventions is that they cannot guarantee higher-level change in clinician behavior or health systems that would directly impact health outcomes. However, educational interventions are a productive starting place for change, as they allow complex organizations like LHNs to communicate network priorities to individual sites and clinicians, and to motivate and measure changes in knowledge, skills, and attitudes. A specific limitation of the intervention delivery was the length of the curriculum, which limited time for open discussion after the presentation and may have reduced available time for participants to take the pre/post surveys. These limitations were partially addressed during the curriculum revision, but remain important considerations for future use of this intervention format. There are also potential biases in self-reported surveys such as social desirability bias that can influence responses to the questions both on confidence and intended use of motivational interviewing and changing prescribing practices. While ensuring the anonymity of participants for this educational intervention does not fully address this concern, it likely mitigates the degree of bias. Finally, participants may have been primed to be interested in physical health, since it has been a focus area for research and intervention development within BD^2^.

## CONCLUSION

Delivering a brief educational intervention using the accepted format of a Grand Rounds presentation allowed us to reach and learn from the experiences of 395 participants at 11 BD^2^ Integrated Network sites. Our intervention was successful in increasing clinicians’ confidence to modify their prescribing practices to favor approaches that can reduce weight liability and assist patients with weight management. The implementation outcomes of acceptability, adoption, appropriateness, and fidelity were assessed and found to be positive, suggesting the potential to reuse this intervention format to deliver targeted teaching in other areas of importance, such as substance use screening and brief intervention in BD care.

## Data Availability

All data produced in the present study are available upon reasonable request to the authors

## ACKNOWLEDGEMENTS

This research was funded in whole by Breakthrough Discoveries for thriving with Bipolar Disorder (BD²; https://ror.org/00z5dw933). We would like to acknowledge the individuals who presented at each Grand Rounds site as well as the members of the BD2 Implementation Workgroup for their feedback on the presentation. We also gratefully acknowledge the participants in two Peer Councils from the Depression and Bipolar Support Alliance who shared insights from their experience that informed BD^2^’s focus on physical health.

## Supplement

**Supplemental Table 1:**
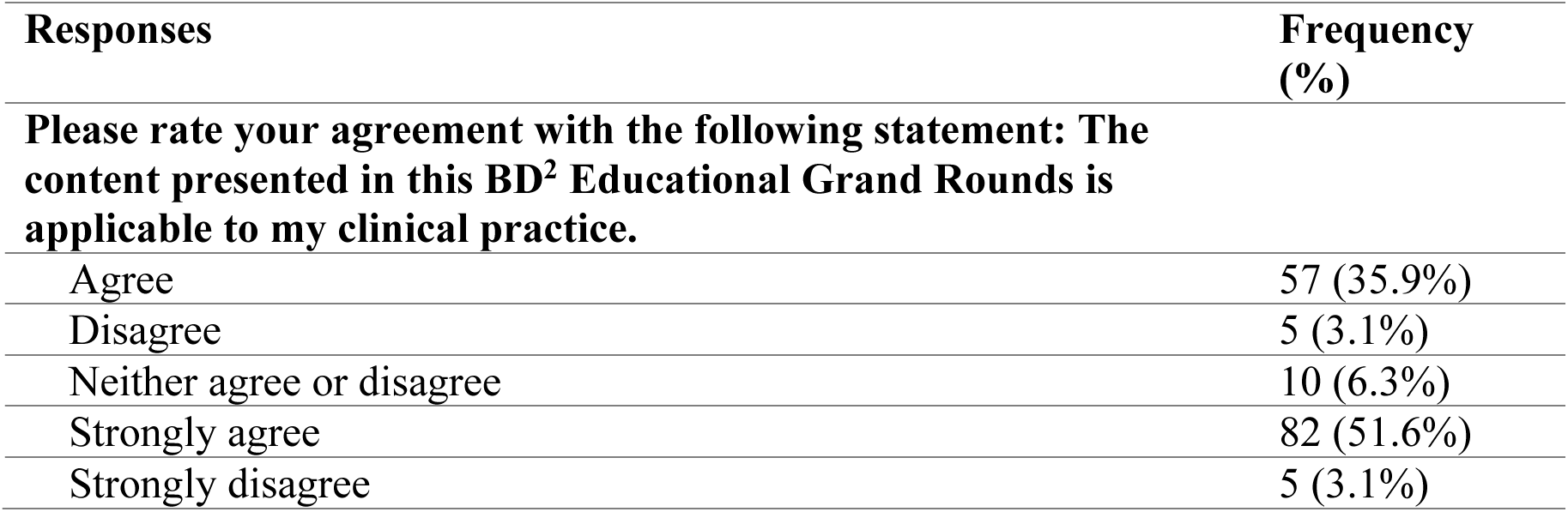
Intervention Applicability to Clinical Practice.

| **Responses** | **Frequency (%)** |
|---|---|
| **Please rate your agreement with the following statement: The content presented in this BD<sup>2</sup> Educational Grand Rounds is applicable to my clinical practice.** |  |
| Agree | 57 (35.9%) |
| Disagree | 5 (3.1%) |
| Neither agree or disagree | 10 (6.3%) |
| Strongly agree | 82 (51.6%) |
| Strongly disagree | 5 (3.1%) |

**Supplemental Table 2.** Pre-to-Post Intervention Shifts in Self-Reported Prescribing Confidence.

| **Prescribing Confidence Questions** | **Pre-Intervention Mean (SD)** | **Post-Intervention Mean (SD)** | **Mean Change Score [95% CI]** | **Webb Bootstrap *p*-value** |
|---|---|---|---|---|
| **Antipsychotic treatment options with lower risk of adverse metabolic side effects** | 3.56 (0.97) | 4.05 (0.73) | 0.5 [0.28, 0.72] | <0.001*** |
| **Metformin** | 3.5 (1.08) | 4.05 (0.73) | 0.6 [0.37, 0.82] | <0.001*** |
| **Naltrexone-bupropion and/or phentermine-topiramate combination treatment for weight loss** | 2.27 (1.2) | 2.86 (1.12) | 0.61 [0.39, 0.84] | <0.001*** |
| **GLP-1 agonists and/or GLP-1/GIP dual agonists** | 1.67 (1.02) | 2.45 (1.03) | 0.79 [0.57, 1.02] | <0.001*** |

*Note:* All outcomes measured on a 5-point Likert scale ranging from not at all confident (1) to extremely confident (5). Mean change scores represent post-intervention minus pre-intervention values; a positive score denotes an increase in confidence. Hypothesis testing and *p*-values are derived from a Wild Cluster Bootstrap using Webb’s 6-point distribution weights (9,999 replications) to account for small-sample clusters. Visual distributions of pre-to-post score shifts are provided in Figure 2.

## APPENDIX A: TECHNICAL APPENDIX

### Curriculum Development Approach

#### General Needs Assessment

Drawing on the clinical expertise of the curriculum team members and a review of the literature, we established the general need for provider-facing education about cardiometabolic health promotion in mental health care settings.

#### Targeted Needs Assessment

The LHN leadership team held informal focus groups in early 2024 with individuals with BD to understand lived experience perspectives on factors that promote thriving. Participants consistently identified physical wellness as a key factor promoting overall wellness. Following these early conversations, a Depression and Bipolar Support Alliance (DBSA) Peer Council was organized in October 2024 to further explore lived experience perspectives on physical wellness. Participants identified perceived provider stigma and difficulty communicating with providers as major barriers when discussing physical wellness.

We additionally used BD^2^ cohort data (N=615) to look at physical health and thriving measures.^1^ These analyses showed that BD^2^ participants whose BMI met criteria for obesity had elevated C-reactive Protein, higher triglycerides, higher resting heart rate, fewer steps, poorer functioning (Functional Assessment Short Test), and poorer wellbeing (World Health Organization-Five Well-Being Index).

#### Goals & Objectives

Consistent with the BD^2^ vision that all people with bipolar disorder thrive, the goals of the educational intervention were that providers at BD^2^ sites have up-to-date knowledge of the importance of physical wellness in BD, including how prescribing behavior affects physical wellness, and that providers build skills for having conversations with patients about physical wellness. In service of these goals, the content of the educational intervention described the importance of physical wellness in BD, described mechanistic impact of obesity-related pathophysiology, explained how pharmacologic prescribing can support physical wellness, and reviewed MI/ME skills to support conversations with individuals with BD about physical wellness. The intervention content was supported by BD^2^ cohort data, evidence from the literature, and case-based examples.

#### Educational Strategies

We selected a Grand Rounds presentation as the educational strategy because Grand Rounds is an institutionalized learning opportunity within academic psychiatry and psychology that helped to make our educational intervention legible and promote acceptability at BD^2^ sites. The intervention included the lecture and time allotted for attendees to complete the pre- and post-session survey.

#### Assessment

Pre- and post-assessments were used to measure changes at the Kirkpatrick levels of *reaction* and *individual learning*. Reaction describes participant satisfaction with an educational intervention, including perceptions of relevance. Individual learning seeks to determine whether an individual’s knowledge, skills, or attitudes changed due to the intervention. The pre/post assessment was conducted using an electronic questionnaire (Qualtrics, Provo, UT).

Questionnaires were designed to be brief, using a display logic linked to an initial question about the participant’s role (licensed prescriber, non-prescribing clinician, trainee, non-clinician, or clinician no longer practicing) to display only relevant questions. Licensed prescribers answered questions about their current prescribing practice and confidence. All clinicians, including trainees, answered questions about MI/ME. All participants answered role and satisfaction questions. Pre- and post-test responses were linked with the use of a participant-created nonsense identifier, which they were asked to create during the pre-test and re-enter when beginning the post-test.

One question, used to measure knowledge change as a result of the Grand Rounds intervention, asked participants to identify the key strategy in motivational interviewing. Prior to the curriculum revision, participants were asked to identify one correct MI/ME strategy from a list. During the curriculum revision, the team revised this knowledge question to see if a different formulation would increase the question’s ability to discriminate. In the revised knowledge question, all of the strategies listed were aligned with MI/ME, such that the correct answer was “all of the above.” To explore how clinicians’ intent to change their practice may be supported by the Grand Rounds intervention, the Curriculum Team also revised the post-test to add a question about clinicians’ comfort with using MI/ME strategies after hearing the Grand Rounds presentation.

#### Program Evaluation

Consistent with the LHS model’s approach to iterative improvement, we conducted a planned curriculum revision after it was tested at the first four sites. The primary changes included streamlining the curriculum, clarifying recommendations, and lightly revising the pre/post-test to improve MI/ME questions. Site teams were permitted to make choices about who presented the curriculum but were discouraged from revising the content.

#### Analysis of Survey Questions

The survey questions included questions assessing baseline prescribing practices: clinician comfort levels prescribing GLP-1 receptor agonists and Metformin, alongside the frequency of prescribing Metformin when a weight-liable antipsychotic was present; perceived relevance to practice; and clinician use, comfort/familiarity, and knowledge with MI/ME skills. The MI/ME items were designed to assess baseline familiarity and confidence at pre-test and intended practice change at post-test, as one way of assessing intent to change that can be attributed to the intervention. Responses to a multiple-choice question measuring participants’ knowledge about the correct clinical use of MI/ME were dichotomized as correct or incorrect.

## Footnotes

1 BD^2^ Integrated Network Study (Dataset Version: 1.2). The study is sponsored by Breakthrough Discoveries for thriving with Bipolar Disorder (BD^2^).

## Notes

### Competing Interest Statement

Alexandra Vinson reports financial support was provided by Breakthrough Discoveries Inc. If there are other authors, they declare that they have no known competing financial interests or personal relationships that could have appeared to influence the work reported in this paper.
Mark A. Frye reports financial support was provided by Breakthrough Discoveries for Thriving with Bipolar Disorder (BD2). Mark A. Frye reports a relationship with Assurex Health that includes: funding grants. Mark A. Frye reports a relationship with Myriad Genetics that includes: funding grants. Mark A. Frye reports a relationship with Baszucki Group that includes: funding grants. Mark A. Frye reports a relationship with Mayo Foundation that includes: funding grants. Mark A. Frye reports a relationship with Carnot Laboratories that includes: consulting or advisory. Mark A. Frye reports a relationship with American Physician Institute that includes: consulting or advisory. Dr. Mark Frye is a guest editor for the JAD Special Issue. He also reports an IP licensing agreement with Chymia, LLC and he may benefit financially from IP commercialization. If there are other authors, they declare that they have no known competing financial interests or personal relationships that could have appeared to influence the work reported in this paper.
David Bond reports financial support was provided by Breakthrough Discoveries for thriving with Bipolar Disorder (BD2). David Bond reports a relationship with University of Washington that includes: speaking and lecture fees. David Bond reports a relationship with University of Vermont that includes: speaking and lecture fees. David Bond reports a relationship with Oklahoma Department of Mental Health and Substance Abuse Services that includes: speaking and lecture fees. David Bond reports a relationship with Aspire Health Partners that includes: speaking and lecture fees. David Bond reports a relationship with University of Minnesota Twin Cities that includes: consulting or advisory. David Bond reports a relationship with University of Minnesota Center for Practice Transformation that includes: speaking and lecture fees. If there are other authors, they declare that they have no known competing financial interests or personal relationships that could have appeared to influence the work reported in this paper.
David J. Miklowitz reports financial support was provided by Negeen Foundation. David J Miklowitz reports financial support was provided by National Institute of Mental Health, US. David J. Miklowitz reports financial support was provided by Baszucki Research Group. Dr. Miklowitz is on the Editorial Board for Journal of Affective Disorders. e had no involvement in the peer review of this article and had no access to information regarding its peer review. Full responsibility for the editorial process for this article was delegated to another journal editor. If there are other authors, they declare that they have no known competing financial interests or personal relationships that could have appeared to influence the work reported in this paper.
Fernando S. Goes reports financial support was provided by BD2. If there are other authors, they declare that they have no known competing financial interests or personal relationships that could have appeared to influence the work reported in this paper.
Samuel T. Savitz reports financial support was provided by Breakthrough Discoveries for thriving with Bipolar Disorder. Samuel T. Savitz reports a relationship with National Institute on Drug Abuse that includes: funding grants. Samuel T. Savitz reports a relationship with National Institute on Alcohol Abuse and Alcoholism that includes: funding grants. If there are other authors, they declare that they have no known competing financial interests or personal relationships that could have appeared to influence the work reported in this paper.

### Author Declarations

Ethical approval was granted by BRANY Central IRB.

## WORK CITED

Achour, V., Faugere, M., Boyer, L., Lancon, C., & Korchia, T. (2026). Cardiometabolic Treatment Gap in Routine Psychiatric Care: A Cross-Sectional Study of 1553 Patients. Acta Psychiatr Scand. 10.1111/acps.70124

Antony, P., S, N., Mathew, K. A., & Menon, B. (2024). Prevalence of Metabolic Syndrome and Its Association With Clinical Correlates and Caregiver Burden in Patients With Bipolar Disorder at a Tertiary Hospital. Cureus, 16(10), e72211. 10.7759/cureus.72211

Biazus, T.B., Beraldi, G.H., Tokeshi, L., Rotenberg, L. de S., Dragioti, E., Carvalho, A.F., Solmi, M., Lafer, B., 2023. All-cause and cause-specific mortality among people with bipolar disorder: a large-scale systematic review and meta-analysis. Mol Psychiatry 28, 2508–2524. 10.1038/s41380-023-02109-9

Binford, S. H., Johnson, M. D., Kennedy, R. S., & Leffler, J. B. (2012). Clinician Education Improves Lipid Monitoring in Patients Taking Second-Generation Antipsychotic Agents, Nationally and Locally. Health Outcomes Research in Medicine, 3(3), e121–e137. 10.1016/j.ehrm.2012.05.002

Cameron, A.C., Gelbach, J.B., Miller, D.L. 2008. Bootstrap-Based Improvements for Inference with Clustered Errors. The Review of Economics and Statistics. 90(3), 414–427. 10.1162/rest.90.3.414

Carolan, A., Keating, D., Marmion, A., Coady, A., Ryan, I. J., Hynes-Ryan, C., O’Donoghue, B., Strawbridge, J. D., & Ryan, C. (2025). Pharmacological interventions to manage cardiometabolic outcomes in adults with severe mental illness: umbrella review. Br J Psychiatry, 1–12. 10.1192/bjp.2025.10476

Correia, J. C., Richard-Lepouriel, H., Chalut-Carpentier, A., & Pataky, Z. (2026). Managing metabolic syndrome in bipolar disorder: multidisciplinary monitoring and treatment strategies. Front Psychiatry, 17, 1699908. 10.3389/fpsyt.2026.1699908

Farache Trajano L, Hayes JF, Launders N, Davies NM, Osborn DPJ, Richards-Belle A. Co-prescription of metformin and antipsychotics in severe mental illness: a UK primary care cohort study. BMJ Mental Health. 2025;28:e301505. 10.1136/bmjment-2024-301505

Fenton, A., Sharps, P., Kverno, K., RachBeisel, J., & Gorth, M. (2021). A 12-Week Evidence-Based Education Project to Reduce Cardiovascular and Metabolic Risk in Adults With Serious Mental Illness in the Integrated Care Setting. J Am Psychiatr Nurses Assoc, 27(2), 134–142. 10.1177/1078390320902825

Ferns, G. (2018). Cause, consequence or coincidence: The relationship between psychiatric disease and metabolic syndrome. Translational Metabolic Syndrome Research, 1, 23–38. 10.1016/j.tmsr.2018.04.003

Foley, T., Horwitz, L.I., 2025. Learning Health Systems. Elements of Improving Quality and Safety in Healthcare. 10.1017/9781009325912

Giménez-Palomo, A., Gomes-da-Costa, S., Dodd, S., Pachiarotti, I., Verdolini, N., Vieta, E., Berk, M., 2022. Does metabolic syndrome or its component factors alter the course of bipolar disorder? A systematic review. Neurosci Biobehav Rev 132, 142–153. 10.1016/j.neubiorev.2021.11.026

Kemp, E., Haighton, C., Faulkner, S., McBride, K., Aquino, M.R.J., Wilson, R., Vasiljevic, M., Robson, C., Loraine, M., Harland, J., Rodrigues, A.M., 2025. A qualitative exploration of service users’ experiences of weight management conversations in a mental health setting. PEC Innovation 6, 100389. 10.1016/j.pecinn.2025.100389

Kirkpatrick, D.L. & Kirkpatrick, J.D., 2006. Evaluating Training Programs: The Four Levels, third ed. Berrett-Koehler Publishers, Inc., San Francisco, CA.

Lee K, Akinola A, Abraham S. Antipsychotic-induced weight gain: exploring the role of psychiatrists in managing patients’ physical health – challenges, current options and direction for future care. BJPsych Bulletin. 2024;48(1):24–29. doi:10.1192/bjb.2023.29

Lilley, Y. (2026). Education Regarding Metabolic Monitoring During Psychotropic Therapy. Journal of Clinical Lipidology, 20(6). 10.1016/j.jacl.2026.05.018

Liu, Y.K., Ling, S., Lui, L.M.W., Ceban, F., Vinberg, M., Kessing, L.V., Ho, R.C., Rhee, T.G., Gill, H., Cao, B., Mansur, R.B., Lee, Y., Rosenblat, J., Teopiz, K.M., McIntyre, R.S., 2022. Prevalence of type 2 diabetes mellitus, impaired fasting glucose, general obesity, and abdominal obesity in patients with bipolar disorder: A systematic review and meta-analysis. J Affect Disord 300, 449–461. 10.1016/j.jad.2021.12.110

Malogianni, E., Alenezi, M.F., Renwick, L., 2025. Barriers and facilitators of accessing primary healthcare for patients with severe mental illness: a mixed-methods systematic review using framework synthesis. BMC Psychiatry 25, 1131. 10.1186/s12888-025-07565-x

Martin, D. J., Ul-Haq, Z., Nicholl, B. I., Cullen, B., Evans, J., Gill, J. M., Roberts, B., Gallacher, J., Mackay, D., McIntosh, A., Hotopf, M., Craddock, N., Deary, I. J., Pell, J. P., & Smith, D. J. (2016). Cardiometabolic disease and features of depression and bipolar disorder: population-based, cross-sectional study. Br J Psychiatry, 208(4), 343–351. 10.1192/bjp.bp.114.157784

Michael, S., & MacDonald, K. (2020). Improving rates of metabolic monitoring on an inpatient psychiatric ward. BMJ Open Qual, 9(3). 10.1136/bmjoq-2019-000748

Motta, F.D. de S., Ruffini, M. de L., Ritter, A.C., Ferrão, S.M., Silva, R.S., Mastella, N. da S., Montezano, B.B., Ajub, E., Kapczinski, F., Pinto, J.V., Passos, I.C., 2026. Bipolar Disorder and the Risk of Cardiovascular Diseases: A Systematic Review and Meta-Analysis of Observational Studies. Acta Psychiatr Scand. 10.1111/acps.70151

Murphy, K. A., & Daumit, G. L. (2023). Establishing a Care Continuum for Cardiometabolic Conditions for Patients with Serious Mental Illness. Curr Cardiol Rep, 25(4), 193–202. 10.1007/s11886-023-01848-z

Olsen, L., Aisner, D. & McGinnis, J.M. Institute of Medicine (US) Roundtable on Evidence-Based Medicine, 2007. The Learning Healthcare System: Workshop Summary. National Academies Press (US), Washington (DC).

Olson CA, Bakken LL. Evaluations of Educational Interventions: Getting Them Published and Increasing Their Impact Journal of Continuing Education in the Health Professions. 2017;37(4):281–284. doi:10.1097/CEH.0000000000000181

Proctor, E., Silmere, H., Raghavan, R., Hovmand, P., Aarons, G., Bunger, A., Griffey, R. & Hensley, M., 2011. Outcomes for Implementation Research: Conceptual Distinctions, Measurement Challenges, and Research Agenda. Adm Policy Ment Health. 38, 65–76. 10.1007/s10488-010-0319-7

Reiter-Brennan, C., Dzaye, O., Davis, D., Blaha, M., & Eckel, R. H. (2021). Comprehensive Care Models for Cardiometabolic Disease. Curr Cardiol Rep, 23(3), 22. 10.1007/s11886-021-01450-1

Rodrigues, A., Kemp, E., Faulkner, S., McBride, K., Jessica Aquino, M.R., Wilson, R., Vasiljevic, M., Robson, C., Harland, J., Loraine, M., Haighton, C., 2025. Assessing healthcare professionals’ experiences of delivering opportunistic, weight-related conversations in a mental health setting: a mixed methods stud. 10.64898/2025.12.16.25342378

Savitz, S.T., Lipschitz, J.M., Burdick, K.E., Lam, A., Shanahan, M., Beck, V.C., Baxi, E.G., Pham, D.L., Altimus, C.M., Frye, M.A., Vinson, A.H., 2025. BD2: A roadmap for learning health networks driving care improvement in bipolar disorder. Journal of Affective Disorders 385, 119376. 10.1016/j.jad.2025.05.036

Scott, D., & Happell, B. (2011). The high prevalence of poor physical health and unhealthy lifestyle behaviours in individuals with severe mental illness. Issues Ment Health Nurs, 32(9), 589–597. 10.3109/01612840.2011.569846

Shin, S., Moon, S., Wang, J., & Choi, Y. J. (2024). Impact of institutional quality improvement initiatives on metabolic monitoring in mental disorder in patients treated with antipsychotics: A meta-analysis of intervention studies. J Glob Health, 14, 04074. 10.7189/jogh.14.04074

Siskind, D., Crompton, D., Suetani, S., Parker, S., & Korman, N. (2018). Metformin prescription in psychiatry. Australasian Psychiatry, 26(1), 107–107.

Smith, C., Myles, H., & Galletly, C. (2017). Developing a metformin prescribing tool for use in adults with mental illness to reduce medication-related weight gain and cardiovascular risk. Australas Psychiatry, 25(4), 387–390. 10.1177/1039856217695704

Thomas, P.A., Kern, D.E., Hughes, M.T., Tackett, S.A., Chen, B.Y., 2022. Curriculum Development for Medical Education: A Six-Step Approach. JHU Press.

Vancampfort, D., Vansteelandt, K., Correll, C. U., Mitchell, A. J., De Herdt, A., Sienaert, P., Probst, M., & De Hert, M. (2013). Metabolic syndrome and metabolic abnormalities in bipolar disorder: a meta-analysis of prevalence rates and moderators. Am J Psychiatry, 170(3), 265–274. 10.1176/appi.ajp.2012.12050620

Viglione, L., & Short, B. L. (2021). Metabolic screen and intervene: improving mental health inpatient metabolic monitoring. Australas Psychiatry, 29(3), 289–293. 10.1177/1039856220936147

Webb, M. D. (2023). Reworking wild bootstrap-based inference for clustered errors. Canadian Journal of Economics/Revue canadienne d’économique, 56(3), 839–858. 10.1111/caje.12661

Wulsin, L. R., Blom, T. J., Durling, M., Welge, J. A., DelBello, M. P., Adler, C. M., McNamara, R. K., & Strakowski, S. M. (2018). Cardiometabolic risks and omega-3 index in recent-onset bipolar I disorder. Bipolar Disord, 20(7), 658–665. 10.1111/bdi.12633

